# Measurement of performance bias in an AI based Type II Diabetes co-morbidity decision support tool

**DOI:** 10.64898/2026.12.04.26369667

**Authors:** Philippa Ryan, Berk Ozturk, Tom Lawton, Laura Fearnley, Ibrahim Habli

## Abstract

**Objective:** To determine whether an AI-based Type II diabetes (T2D) co-morbidity decision support tool exhibited bias for patients with different socio-economic backgrounds.

**Methods and Analysis:** Training and test data was extracted including information on the Index of Multiple Deprivation (IMD) for T2D patients. Test sets were divided across two groups of the most deprived and more affluent patients. Two different versions of the AI model were created, one used data imputation to compensate for missing data across a large data set, the second used a much smaller number of complete records. Tests were run for both models to measure the false positive (FP) and false negative (FN) rates across both patient groups.

**Results:** Tests indicated that the most deprived patients had a higher proportion of FP and FN predictions i.e., worse performance for those patients. The bias appeared greater when using data imputation.

**Conclusions:** A plausible AI model with good performance can hide different error rates across different deprivation groups, leading to less accurate diagnoses hence less positive outcomes for one group of patients. Transparency about the AIs uneven performance should be provided to clinicians and patients prior to deployment. Improvements in data collection, particularly for more deprived patients, could increase training data available, thus reducing the need for imputation and, hence, the risk of bias.

**Key Message:** *What is already known on this topic:*

- The performance of Artificial Intelligence (AI) and Machine Learning (ML) systems is dependent on the quality of training data used for its development. Imbalanced data can lead to bias, meaning the AI has better performance for some demographics than others.

*What this study adds:*

- The study demonstrated that the AI tool had a measurably poorer performance for patients with a background of higher deprivation in testing. The use of data imputation may inflate the rate of bias.

*How this study might affect research, practice or policy:*

- Provides a method for quantitative assessment of bias, supporting transparency about known risks and bias to inform clinicians, patients and decision makers. Data collection practice could be improved to reduce the problems of missing data.

## Introduction

The use of Artificial Intelligence (AI) in healthcare applications is growing rapidly, including for diagnosis and clinical decision support [1][2][3]. Current legislation and policy promote transparency as a key concern [4], particularly where there are uncertainties in performance [5]. This is because good overall model performance does not necessarily imply equitable performance across patient subgroups. Transparency means we are open about the risk of bias [6][7] for individuals and across different patient groups. Specifically, frameworks such as TRIPOD+AI recommend evaluating model performance in key subgroups, including sociodemographic groups [8].

We previously developed a Type 2 Diabetes (T2D) AI based clinical decision support tool (AI-DST). T2D is a prevalent lifelong health condition which can develop at any age which, if it progresses, may cause serious co-morbidities and higher risk of other health conditions. The tool predicts high or low risk of specific co-morbidities or events such as hypertension or myocardial infarction (MI). MI is a life-threatening medical emergency, and it is important to predict high-risk and intervene in a timely manner with preventative treatment. The AI model in the tool demonstrated good average performance (across all patient groups) but there were concerns about whether imbalance in the training data could lead to poorer performance for patients with a background of higher deprivation. We were unable to measure bias for this model, due to missing data about patient socio-economic background. This leads to both a safety concern about treatment and an ethical concern about potentially exacerbating healthcare inequalities [9]. As a result, it was decided to develop a new version of the AI model using the same training methods [10][11], but using different data sets and tests to examine bias.

The AI-DST is designed to be used in conjunction with a clinical consultation with the patient, providing an independent assessment of risk to assist the clinician’s decision of whether to recommend different treatment options [12]. An AI output which differs to the clinician’s assessment could influence decision making. A False Negative (FN) prediction could mean a high-risk patient is not given appropriate care. Alternatively, a False Positive (FP) could lead to unnecessary treatment. More FN/FP outputs for one patient group than another indicates bias.

The AI-DST models were trained using data from the Connected Bradford patient database [13], which contains over a million individual entries for patients around the region of Bradford, UK, and tens of thousands of T2D patients (see detailed information in the next section). There is data imbalance, with more missing clinical data for patients with a low Index of Multiple Deprivation (IMD). IMD considers relative deprivation in different areas of England, looking at income, employment, education, health and disability, crime, housing and living environment, and low IMD indicates a more deprived background [15]

Missing data may be significant, and not just a defect in the data, as it can be due to factors such as tests not being performed, data entry errors, more difficulty accessing clinics for some patients, different data collection practice at individual clinics, or a patient being too unwell to attend a clinic. Preliminary experiments showed that training AI using missing (empty) data fields led to poor performance, so this was not pursued as an alternative development approach [14]. Nevertheless, this is a potential indicator of healthcare inequality, motivating deeper analysis into performance of the AI-DST for patients of different backgrounds.

Traditional AI development practice uses data imputation to compensate for missing information (creating synthetic values based on similar cases) to improve average performance for all patient groups [14]. We are concerned that the data imputation and imbalance could lead to additional bias [12][14], so we performed extra tests to examine this possibility.

The research contributions of this paper are 1) an analysis of the AI training data to review data imbalance, 2) a method for measuring potential bias for the AI-DST which could also be used for similar decision support tools which use patient data for predictions and 3) results showing measurable bias (worse performance) for one group from our test sets. After presenting the method and results, we discuss the implications of our results on data gathering, ensuring transparency at the point of delivery and safety assurance prior to deployment.

## Materials and Methods

The methodology was divided into three stages. First, we analysed the training data to establish the nature of the imbalanced data. Then we developed two different models for the two data sets identified. Finally, the models were tested to establish if biases in performance were found.

### Training data analysis

We extracted over 60,000 patient records from the training database [13] all of which had both T2D and IMD information. Each patient record contains 14,000 different data fields which contain medical information or personal characteristics, e.g., Body Mass Index, age, gender, creatinine levels. Some of these have suffered Myocardial Infarction (MI) and some did not. Patients in both situations are added to the training set to develop an effective predictive model across the whole population.

There are a lot of data fields irrelevant to our model, so these were reduced to a set of Features of Importance (FoI) by looking for data relevant to, and most common to, the selected T2D patients. The FoI are shown Figures 1-4. On average there was around 9.6% of missing data fields within the filtered patient set, distributed relatively evenly across the different FoI. This means there was no skew in the *type* of data which was missing, e.g., it was not the case that more BMI data was missing compared to age or blood test results. We then separated the records into two groups: IMD 1-2 (Group A - deprived) and IMD 3-10 (Group B - affluent) [15]. For Group A there was a missing data rate of 9.96%, as opposed to 8.55% in Group B. The total number of records in Group A is 30,371 and in Group B is 29,783. This has a 50:50 split in total data record numbers between the more socially and economically deprived patients and more affluent patients. But the missing data rates show data imbalance in our data set with more for one group than the other.

**Figure 1.**
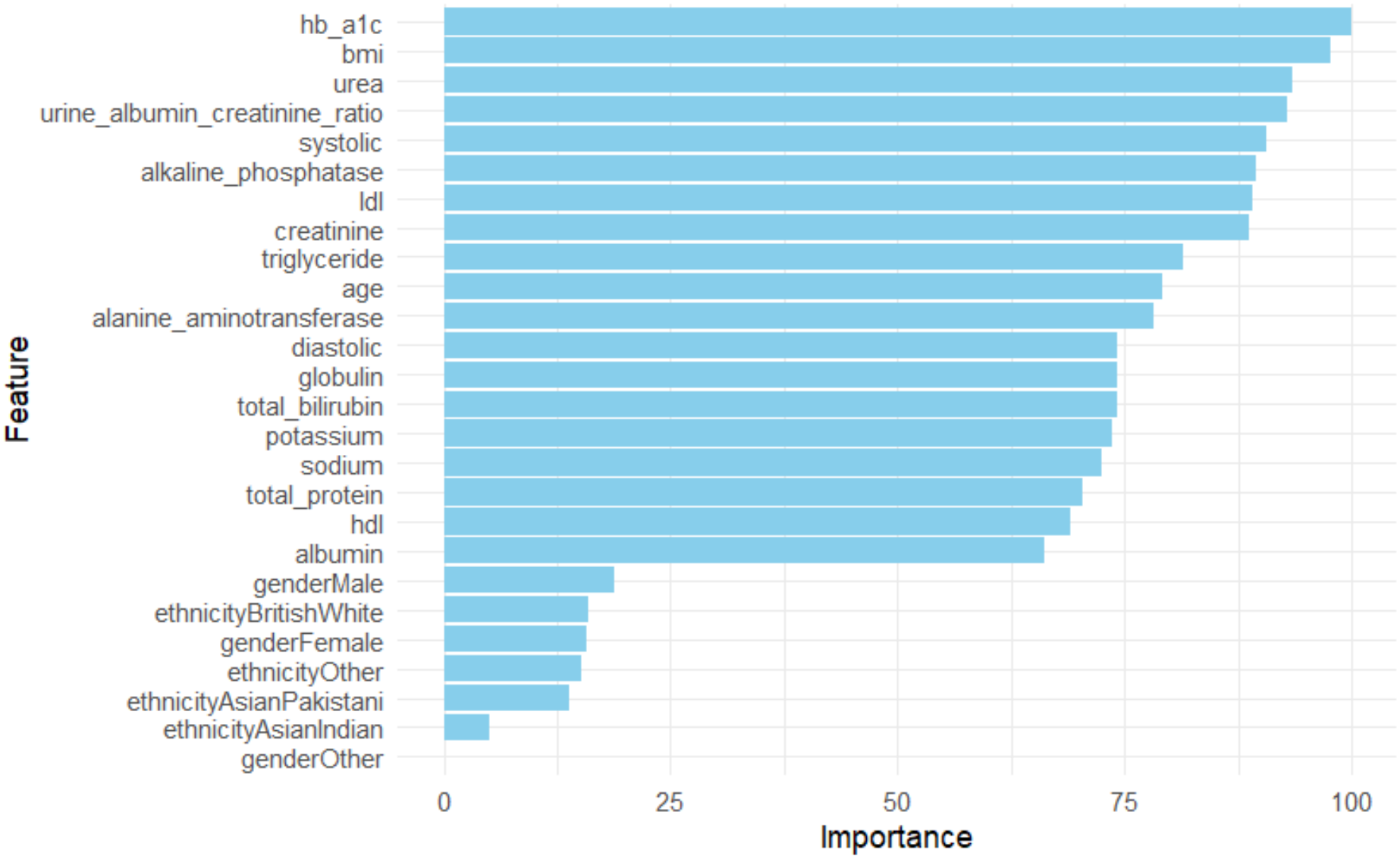
Group A (deprived) with Imputation FOI

**Figure 2.**
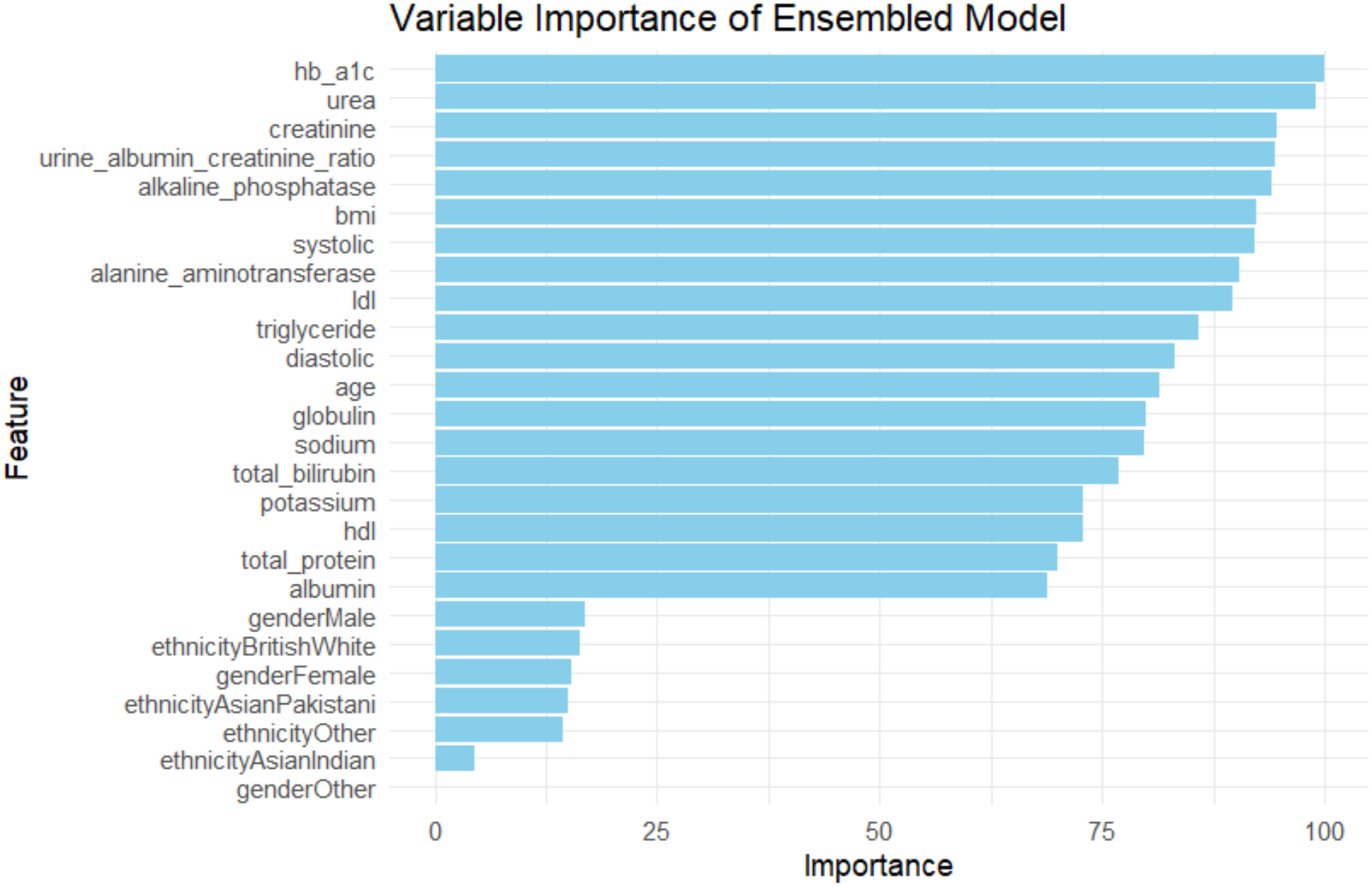
Group B (affluent) with Imputation FOI

**Figure 3.**
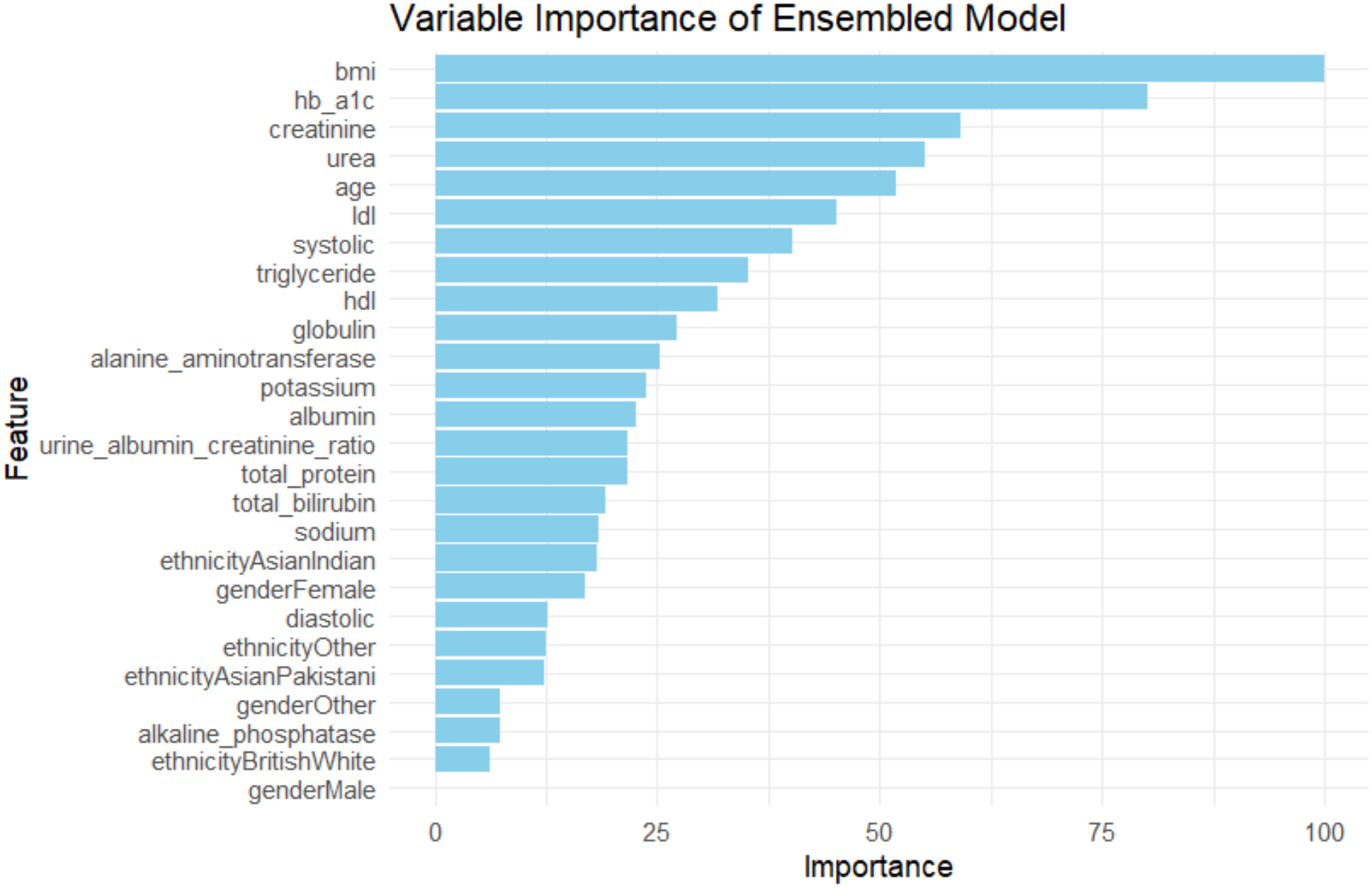
Group A (deprived) without Imputation FOI

**Figure 4.**
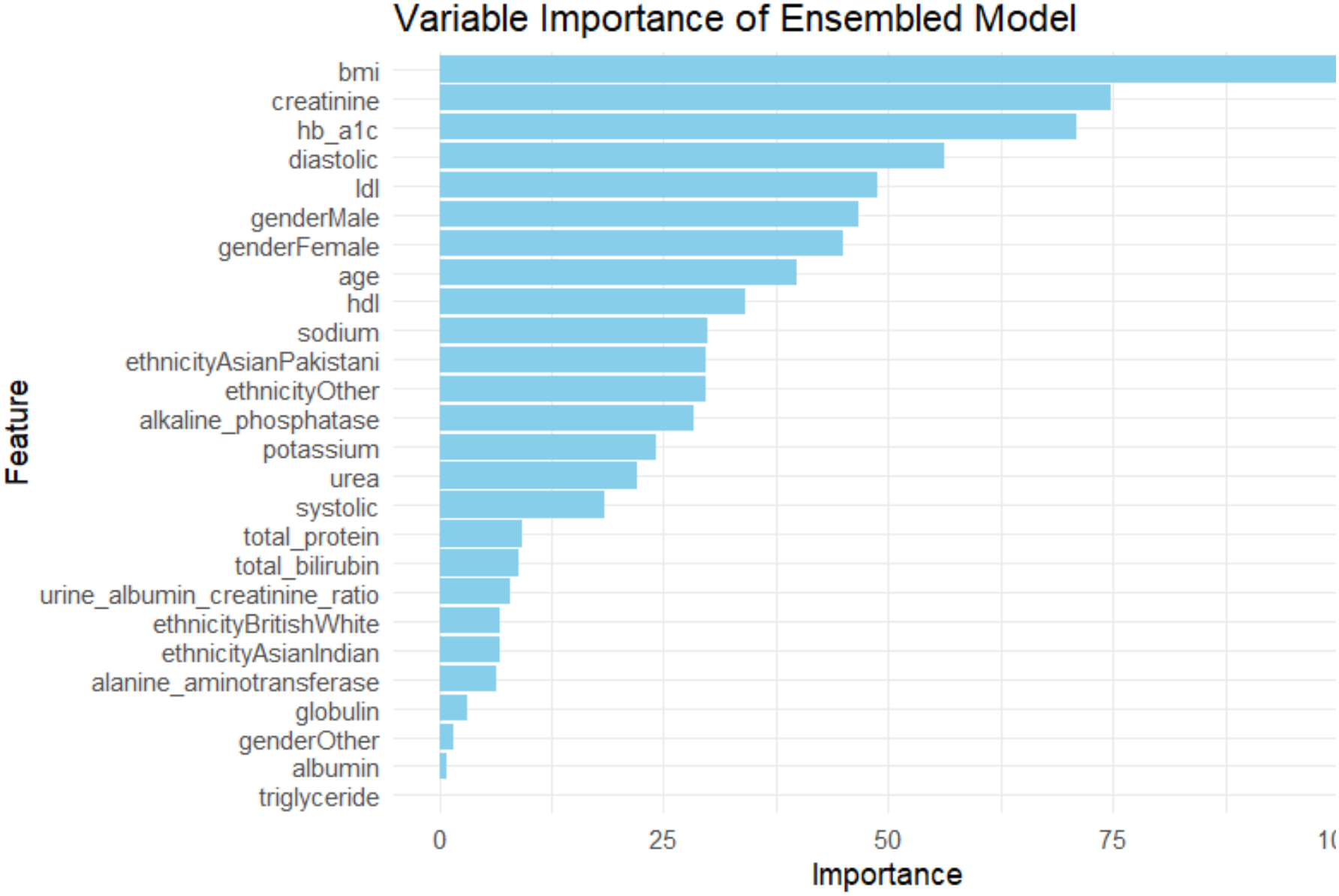
Group B (affluent) without Imputation FOI

We also filtered the records with IMD data to examine how many had no missing information at all for the chosen FoI. This data set had 7586 records for which Group A (deprived) had 2118 records and Group B (affluent) had 5468, which need to be further divided into training and test sets. This set has an imbalance between total record numbers of 28:72 and is a further indicator of overall problem of less complete clinical data for the more deprived patients.

A training set of just 7586 records would lead to an AI model prone to overfitting. Overfitting occurs when AI is too narrowly trained to a data set and cannot generalise to a larger population. In this case, overfitting would narrow to a small group of patients and would not be useful in a clinical setting. This is why data imputation was considered necessary to broaden and enhance the larger training data set for better average performance. Based on our previous work we allowed 10% data imputation [14] as this did not impact the average performance across the whole patient population. However, we used the smaller set to measure bias again, and see if there was less bias without data imputation.

### 2.2 AI model training and testing

Missing data values in the training set were imputed via bagged trees. Bagged trees generate multiple imputed datasets, each containing estimations for missing values, and then combine the results for the final estimations. Data imputation is commonly used in medical applications of AI to combat missing data [2][18]. An issue to note is data imputation provides estimations which may not be clinically valid for a patient; but the bagged tree method is known to be robust to missing values and provides stable results within observed data ranges. The AI-DST was then built from an ensemble of different AI models, whose outputs are combined to determine a high/low prediction. The ensemble includes a combination of Naive Bayes, Neural Network, Random Forest and Support Vector Machine models. Previous work showed using an ensemble method gave the best average performance [10].

One other element of potential data imbalance is the number of records with and without MI events. This has been compensated for with appropriate performance scores [11]. Model performance was measured using accuracy and F1. Accuracy is the performance value of the closeness of the predicted value to the known value. F1 is useful when dealing with imbalanced datasets. F1 is the harmonic mean of the precision and recall of the ML model and is used to see the model’s ability to minimize the False Negatives and False Positives. Accuracy and F1 were selected as the primary performance metrics because, in comorbidity-risk prediction, it is clinically critical to demonstrate that the model keeps both false positives and false negatives to a minimum.

The AI-DST with the larger training set (using data imputation) has an accuracy score of 0.8791 and F1 score of 0.8775 across all patient groups which was considered a good performance^1^. We then tested the AI’s FP/FN rates across Groups A (deprived) and B (affluent) with the two different test sets to assess the impact of the data imbalance. The test set included the imputed data values which provided a larger set of tests and represents the normal way in which the AI-DST would be tested.

A second ML model was developed using only the patient records with complete data values. Although this second set was significantly smaller (and hence there is high uncertainty about overfitting) it provides a comparison for our bias measure with no potentially clinically invalid values from imputation.

We compared the FN/FP rates for the different test sets and different groups, considering how many patients could be impacted. We also examined which FoIs influenced the outputs from the AI-DST to look for unexpected ordering or weighting of data in each of the test sets. The reason for this was to examine whether the AI-DST was using patient data in a similar way for each group, indicating consistent behaviour.

## Results

### FN/FP rate results

The results of the tests are presented in . The two sets of tests are separated (the first with imputed data and the second with no missing data). The number of test cases is shown, along with the FP and FN rates and how these could translate to numbers of impacted patients per 1000 using the system. FP/FN rates are determined from whether the test record indicated the patient had suffered MI.

For the first tests using imputed data records, the FP and FN rates are larger for Group A (deprived) than Group B (affluent). Translating this in terms of impacted patients this would indicate 38 more patients from Group A would receive a FP MI risk prediction, and 63 more a FN (per 1000).

There are also greater FP/FN rates for Group A indicated by our control set of tests, although these appear much lower. Using these results per 1000 patients it would indicate 8 more patients from Group A would receive a FP MI risk prediction, and 16 more a FN. As noted, we have less confidence in this model due to the small number of data records available.

For both sets of tests a quantifiable increase in poorer performance for Group A (deprived) is indicated. The results further suggest that the bias is worse when using data imputation. We discuss this in the discussion section below.

**Table 1.**
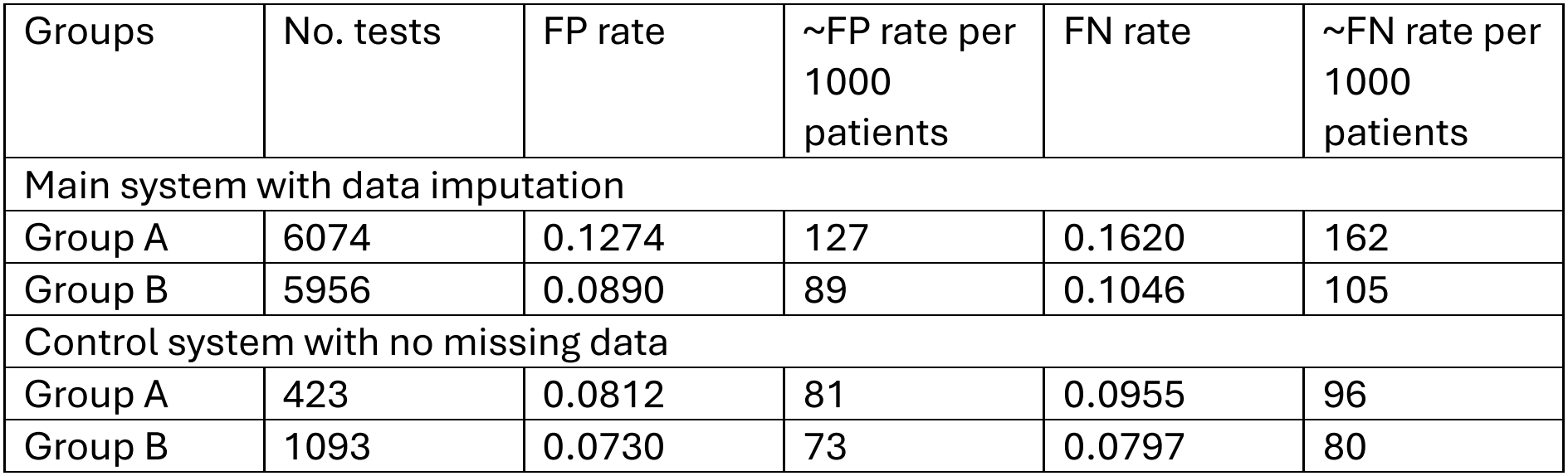
False Positive and False Negative rates for the AI-DST and control.

| Groups | No. tests | FP rate | ~FP rate per 1000 patients | FN rate | ~FN rate per 1000 patients |
|---|---|---|---|---|---|
| Main system with data imputation |  |  |  |  |  |
| Group A | 6074 | 0.1274 | 127 | 0.1620 | 162 |
| Group B | 5956 | 0.0890 | 89 | 0.1046 | 105 |
| Control system with no missing data |  |  |  |  |  |
| Group A | 423 | 0.0812 | 81 | 0.0955 | 96 |
| Group B | 1093 | 0.0730 | 73 | 0.0797 | 80 |

### 3.2 Individual FoI impact on AI over the two groups

Figures 1-4 have explainability charts using Shapley values for the two AI models. These show which FoI had most influence over the different predictions for each of the different test groups. For example, with Group A (deprived) when using imputation in development (), *hba1c* and *bmi* data was most influential in the high/low risk predictions, whereas for Group B (affluent) *hba1c* and *urea* data had most influence (). The explainability charts were examined to see whether there were variations in types of clinical data being used by the AI when predicting for the different groups.

Whilst there is some variation in the order of the patient data in the FoI between the imputed test sets (and), the importance weighting between them did not differ greatly. Medical data had much more influence on the outcome than personal characteristics such as ethnicity and gender.

However, when looking at the non-imputed data test sets (and) the charts indicate that for group B () personal characteristics (such as *age*) had a greater influence on the predictions. Additionally, relative weight of the different data fields dropped off much more quickly for the complete data tests and some of the medical data had very limited impact on the AI-DST predictions at all. As noted previously, this training and test set was much smaller and more prone to issues such as overfitting.

## Discussion

From a practical perspective, we are concerned with how during a clinical consultation the AI-DST could lead to a situation where patients receive inaccurate predictions, but also whether one set of patients is more poorly served than another and that healthcare inequalities can be exacerbated.

There are three scenarios to consider from a safety and ethical perspective:

1. the clinician disagrees with the AI-DST’s assessment of risk and they are persuaded incorrectly that their concerns are wrong
2. the clinician disagrees with the AI-DST’s assessment of risk and overrules an incorrect prediction (the ideal case)
3. the clinician disagrees with the AI-DST’s assessment of risk and overrules a correct prediction

We note the order in which the results are reviewed (before or after the initial clinical assessment) may make a difference. In some cases, clinicians may be more prone to agree or disagree with the AI, depending on their trust in its performance. Decisions are not made in isolation, and risks would be discussed with the patient whatever the outcome.

In either case there is a risk that the AI-DST facilitates an incorrect decision, which could lead to harm. Of particular concern is whether the Group A (deprived) patients are more likely to get incorrect AI model outputs, which could mean they receive poorer care. As Group A patients are known to have more difficulties accessing health services this would exacerbate health care inequalities. For the purposes of this paper, we have assumed that the AI-DST is always used as part of a clinical review, but if it was used in isolation just by the patient the risk of incorrect care is likely to be greater.

The results of the tests for the two different groups showed both had FN/FPs, however, the FN/FP rates measured were greater for Group A (deprived) than Group B (affluent) in both sets of tests. In particular, the FN rates (which could potentially lead to no intervention for a patient) were higher for Group A, and much more so for the data imputed training approach.

It has been noted that for the second set (no missing data) a much smaller set of training data was available and the number of tests was lower (423 Group A and 1093 for Group B - see). Additionally, the distribution between the two groups was less even. The FoI visualisations (Figures 3-4) showed a less consistent distribution of weightings which influenced the outcomes. Therefore, there is high degree of uncertainty in the results being fully reflective of performance and bias. As a control set of data though, it could indicate that bias is smaller when no imputation is used during training.

According to recommended practice [4] a risk assessment for all ML enabled medical devices should investigate bias. If bias is a credible issue, then identifying mitigations to reduce its impact are recommended. For example, when using the AI-DST we can present the high/low risk assessment to the clinician (and potentially the patient) with a warning and explanation of why results could be less reliable for a particular patient (e.g., if that patient was within the 1-2 IMD bracket). Additionally, explainability charts such as Figures 1-4 can show the influence of data for an individual prediction, providing further transparency on the AI model’s behaviour. If the FoIs with most impact do not appear to be relevant for the patient this can help a clinician using the tool assess whether it has provided a valuable output. Training for clinicians would be needed to ensure these risk reducing measures are understood in context.

To avoid exacerbating healthcare inequalities, bias would ideally be reduced or removed during design, but doing so is challenging because is difficult to conclusively determine exactly why the bias towards poorer performance occurs. One possibility is that there are underlying medical or other differences between the two groups and the data imputation is creating more invalid information for Group A. For example, as IMD1-2 patients come from more deprived backgrounds they may have poorer diets or other different characteristics which are masked by the data imputation. Ideally more complete training data would be used, so no or less data imputation is needed during training, thus reducing the problem. This requires more tests for T2D patients and monitoring of incidence of MI to gather information. We could also examine different imputation methods to see if they achieve better results, or to develop imputation methods based on characteristics in each group.

A further alternative is to train the AI with a larger dataset without compensating for the missing information. One advantage of such an approach is that it doesn’t hide where patients have missed appointments and doesn’t create potentially invalid medical data. Some initial tests attempted to do this, but the AI was unable to adequately compensate and tests showed poorer average performance [14].

Finally, when examining the influence on the predictions of the various FoI similar orderings were found for 3 out of the 4 test sets. The complete data set tests for Group B had very different FoI ordering, which could potentially indicate additional uncertainty in the AI-DSTs performance for that group from that model. Expert review of the FoI could assist in determining whether the ordering was unexpected. Again, we would recommend transparency about any known uncertainty in the performance.

## Conclusions

This paper presents the results of tests to quantify bias for a T2D decision support tool across two patient groups (IMD 1-2) and (IMD 3-10) with T2D. The results showed poorer performance (more FN/FP) for Group A (the patients with deprived backgrounds), which could exacerbate health inequalities by leading to poorer quality of care for them.

This paper provides a concrete example of an AI model where plausible feature importance and good overall performance can hide different error rates across different patient deprivation groups. Using better quality training data with fewer or no missing data points would reduce the bias problem. For this example, it would require closer monitoring and testing of T2D patients to establish their medical status.

The opaque nature of AI means it’s performance cannot be fully understood and establishing the reasons for bias and reducing them during design is extremely difficult. Being transparent about identified issues could help mitigate the risks leading from incorrect outputs when in use.

## Data Availability

All data produced in the present study are available upon reasonable request to the authors

## Acknowledgments

This study is based on data from Connected Bradford (REC 18/YH/0200 & 22/EM/0127). The data is provided by the citizens of Bradford and district, and collected by the NHS, DfE and other organizations as part of their care and support. The interpretation and conclusions contained in this study are those of the authors alone. The NHS, DfE and other organizations do not accept responsibility for inferences and conclusions derived from their data by third parties. This work was supported by the Centre for Assuring Autonomy, a partnership between Lloyd’s Register Foundation and the University of York, and the UKRI project (EP/W011239/1)“Assuring Responsibility for Trustworthy Autonomous Systems”.

## Footnotes

1 There is no standard or objective benchmark of what constitutes acceptable performance, but values too close to 1 usually indicate overfitting to the training data set and much lower values show limited ability for the AI to generalise to the problem.

